# Neuropathological abnormalities in 1161 patients with schizophrenia

**DOI:** 10.64898/2026.12.28.26371537

**Authors:** Hannah Emily Smith, Clara Simonsen, Mette Scheller Nissen, Martin Wirenfeldt Nielsen, Anders Kristian Haakonsson, Lindsey Sinclair, Joseph Vijayanathan, Morten Blaabjerg, Michael S Zandi, Jonathan P Rogers

**Affiliations:** UCL Queen Square Institute of Neurology, University College London, London, UK; Department of Neurology, Odense University Hospital, Odene Denmark; Dept of Neurology, Odense University Hospital, Denmark; Department of Pathology, University Hospital of Southern Denmark, Esbjerg, Denmark; Department of Regional Health Research and BRIDGE (Brain Research - Inter Disciplinary Guided Excellence), University of Southern Denmark, Odense, Denmark; OPEN // Open Patient data Explorative Network, Odense University Hospital, 5000 Odense, Denmark; Department of Psychiatry, University of Southampton, Southampton UK; University College London Medical School; Department of Clinical Research, University of Southern Denmark, Odense, Denmark; UCL Department of Neuroinflammation, Queen Square Institute of Neurology, London; Division of Psychiatry, University College London, London, UK; Department of Neuropsychiatry, National Hospital for Neurology and Neurosurgery, London, UK

## Abstract

**Background:** The neuropathology of schizophrenia remains poorly understood, and whether distinct clinical phenotypes are associated with different neuropathological patterns remains unclear.

**Methods:** This study examined the neuropathology of schizophrenia using a cross-sectional analysis of archived neuropathological records from post-mortem brains in the Danish Brain Collection, collected between 1945 and 1982. The analysis had two aims: first, to characterise the nature and frequency of documented macroscopic neuropathological findings in individuals diagnosed with schizophrenia; and second, to determine whether these findings differed between individuals with and without recorded catatonia.

**Outcomes:** Neuropathological reports were examined for 1161 individuals with schizophrenia, of whom 551 (47.5%) were female, with a mean (SD) age at death of 68.4 (14.3) years. Recorded neuropathological abnormalities, excluding age-related changes and lobotomy-related pathological changes, were identified in 969 individuals (83.5%). Vascular pathology was the most frequently recorded finding (777, 66.9%), followed by age-related changes (373, 32.1%) and neurodegeneration (311, 26.8%) (of which Alzheimer’s pathology was present in 170, 14.6%). Although the overall frequency of recorded neuropathological abnormalities did not differ between individuals with and without catatonia (adjusted OR 0.82, 95% CI 0.44–1.53), neurodegeneration was associated with catatonia (adjusted OR 2.12, 95% CI 1.32–3.43).

**Interpretation:** In what is – to our knowledge – the largest study of postmortem brains in schizophrenia, we found that neuropathological abnormalities are the norm rather than the exception, but their nature is heterogeneous. Catatonia may represent a distinct phenotype characterised by increased neurodegenerative pathology.

**Funding:** National Institute for Health and Care Research (NIHR), Wellcome, Alzheimer’s Research UK, James Tudor Foundation, and Vivensa Foundation.

## Introduction

Research into the neuropathology of schizophrenia began more than a century ago and, despite extensive post-mortem research between the 1910s and 1950s, no reproducible lesions were identified, leading to schizophrenia being termed the “graveyard of neuropathologists”^1^. Nevertheless, recent decades have seen significant progress in identifying, and excluding, possible structural abnormalities ^2,3^ The null hypothesis—that schizophrenia is merely a “functional” psychosis without a structural basis—can no longer be sustained; ‘signs of life’ have appeared in ‘the graveyard’ ^4^

The nature and origins of these structural abnormalities, however, remain uncertain. Whether schizophrenia is primarily a neurodevelopmental disorder or the result of neurodegenerative processes remains a long-standing debate in biological psychiatry ^5^. Although the neurodevelopmental model is widely accepted, the extent to which neurodegenerative changes contribute to schizophrenia, especially in later life, is unclear. Post-mortem studies have produced conflicting findings. Stevens ^6^ reported increased fibrillary gliosis in approximately three quarters of 25 brains from individuals with schizophrenia; however, a larger prospective post-mortem study of 56 patients with schizophrenia and 56 age and sex matched controls by Bruton et al. ^7^ found that an apparent increase in fibrous glia disappeared once cases with Alzheimer’s pathology, cerebrovascular disease and focal pathology were excluded, suggesting that the gliosis was attributable to co-existing neuropathology rather than schizophrenia itself.

The possibility that schizophrenia involves neurodegenerative processes has also been explored through post-mortem studies of Alzheimer’s pathology. Earlier studies suggested that individuals with schizophrenia have increased Alzheimer’s disease pathology ^8^, although subsequent studies failed to replicate these findings ^9,10^. More recent evidence remains mixed, with a post-mortem study of older individuals with schizophrenia identifying recognised neurodegenerative disease in some individuals, while others met clinical criteria for dementia despite the absence of corresponding neuropathological diagnoses ^11^. Recent genetic evidence has also identified partially shared genetic susceptibility between schizophrenia and Alzheimer’s disease and related dementias, including overlapping signals at chromosome 16p11.2 ^12^

However, the heterogeneity of schizophrenia raises the possibility that neuropathological differences between distinct phenotypes may be obscured when the disorder is considered as a single condition. One such phenotype is catatonia. Catatonia was first described by the German psychiatrist Karl Ludwig Kahlbaum in 1874 as a *“symptom complex in which certain somatic, namely likewise muscular, symptoms accompany certain mental manifestations”* ^13^. Historically closely associated with schizophrenia, catatonia was formerly classified as one of its subtypes ^14^. However, this conceptualisation has progressively changed, with schizophrenia subtypes having been largely abandoned because they failed to reliably distinguish distinct forms of the disorder ^15^ and catatonia becoming increasingly recognised across a range of other psychiatric and neurological conditions ^16,17^. In ICD-11, catatonia is now recognised as an independent diagnostic category ^18^, although its longstanding relationship with schizophrenia continues to be clinically important ^19^ and it remains a diagnostic specifier for schizophrenia in the DSM-5 ^20^

The neuropathology of catatonia remains poorly understood, with modern post-mortem studies still lacking ^21^. Historical post-mortem studies of catatonia described heterogeneous neuropathological abnormalities, including meningeal, vascular, ventricular, and grey and white matter changes, cerebral oedema and atrophy, although their exact anatomical localisation was often missing or imprecise. Notably, Kahlbaum described brain atrophy in patients with longer illness duration, whereas shorter-duration cases were characterised predominantly by vascular congestion, tissue softening and exudative changes ^21^. Neuroimaging studies have identified structural and functional abnormalities across multiple brain regions ^22,23^, with catatonia increasingly conceptualised as a disorder of cerebral motor network dysfunction rather than a disorder localised to a single brain region ^24^. Interpretation of structural abnormalities is further complicated by the potential confounding effects of antipsychotic medication ^25,26^. Despite these observations, it remains unclear whether catatonia identifies a subgroup of individuals with schizophrenia with a distinct neuropathological profile. To our knowledge, no studies have directly compared post-mortem neuropathological findings in people with schizophrenia with and without catatonia.

We therefore examined neuropathological findings within the Danish Brain Collection to describe the spectrum and frequency of neuropathological abnormalities in individuals with schizophrenia and to determine whether individuals with catatonia exhibited a distinct neuropathological profile.

## Methods

### Study design

This study is (a) a descriptive study of neuropathological findings in individuals with schizophrenia and, (b) among the same participants, a retrospective cohort study examining the association between neuropathological abnormalities (exposure) and catatonia diagnosis (outcome).

### Setting

The study used the Danish Brain Collection. The collection was established in accordance with the legal and ethical standards of its time. However, the brain tissue was obtained and retained for research without the consent of the individuals concerned ^27^. The continued scientific use of the Danish Brain Collection has subsequently been reviewed and approved by the Danish Council of Ethics and the Danish National Committee on Biomedical Research Ethics ^28^. Ethical approval for this study was obtained from the University College London Life and Medical Sciences Research Ethics Committee (Project ID: 1906).

### Participants

Participants were individuals whose brains were included in the Danish Brain Collection. Eligibility criteria were a diagnosis of schizophrenia (including historical equivalents such as dementia praecox), availability of a contemporaneous neuropathological report and age at death of at least 18 and less than105 years. The upper age limit was included as the ages of a few apparently very old patients could not be verified. Patients with other psychotic disorders (e.g. schizoaffective disorder, psychotic depression and bipolar affective disorder) were not included.

### Data processing and neuropathological classification

The original data consisted of basic demographic details, clinical diagnoses (including medical comorbidities), brain regions examined and neuropathological findings. Records written in Latin or Danish were translated into English by the study authors before classifying findings.

One investigator (HS) classified the neuropathological findings blind to catatonia status, consulting with other investigators (JR, MWN, AKH) in cases of uncertainty. An iterative process blind to catatonia status was used to create categories for the abnormalities and to merge these categories. Clinical neurological diagnoses were grouped as intellectual disability, dementia, cerebrovascular disease and structural brain pathology. Brain structures examined for each case were initially retained at their original level of detail. Historical terms referring to the same structure were merged, and individual brain structures were then mapped onto broader neuroanatomical regions. The frequency with which each anatomical region was examined, overall and by decade of brain receipt, is shown in Supplementary Figure S1.

All coding decisions were based on the original wording recorded in the data rather than inference from contemporary diagnostic frameworks. Where both a diagnosis and a pathological finding were recorded, each was coded separately.

For the primary analysis, a composite variable representing any neuropathological abnormality was created, defined as the presence of at least one recorded neuropathological finding, excluding age-related changes and lobotomy-related pathology. A second composite variable, neurodegeneration, was defined by combining Alzheimer’s pathology, Pick’s disease and non-specific neurodegenerative pathology. Age-related changes were classified as such only if they were explicitly attributed to ageing. Age-related changes were not included in the neurodegeneration composite because these were explicitly attributed to ageing rather than a pathological process.

### Statistical analysis

Descriptive statistics were used to characterise the demographic, clinical, and neuropathological features of the study cohort.

For the primary inferential analysis, logistic regression was performed with catatonia status as the dependent variable and the presence of any neuropathological finding as an independent variable. Results were presented unadjusted, and adjusted for sex, age at death, year of death and hospital of origin. Age at death and sex were included as potential biological confounders of the associations examined. Year of death was included to account for changes in psychiatric diagnosis and neuropathological practice over time, while hospital of origin accounted for potential differences in clinical classification, recording practices, treatment and neuropathological assessment.

Secondary analyses used the more common specific neuropathological findings – specifically, vascular pathology, neurodegeneration, and Alzheimer’s pathology – as an independent variable in place of any neuropathological abnormality.

Sensitivity analyses were completed, (a) adjusting for the number of brain regions examined and (b) excluding individuals with a recorded history of lobotomy.

Statistical analyses were performed using Stata/BE version 19.5 (StataCorp LLC, College Station, TX, USA). Statistical significance was defined as a two-sided p value of < 0.05. Observations with missing data for variables included in a given regression model were excluded from that analysis.

## Results

### Sample size

A total of 1,470 cases were assessed for eligibility, of whom 309 were excluded (no schizophrenia diagnosis, n = 9; age outside the eligibility window, n = 9; no neuropathological report, n = 291). There were therefore 1,161 cases in the final sample.

### Demographic and clinical characteristics

Of the 1,161 cases, there were 610 males (52.5%) and 551 females (47.5%). The mean age at death was 68.4 years (SD 14.3). Catatonia was recorded as a clinical diagnosis in 104 (9.0%) cases. Demographic and clinical characteristics of the sample by catatonia status are shown in Table 1.

**Table 1.** Demographic and clinical characteristics.

| Characteristic | Overall (n=1,161) | Catatonia (n=104) | No catatonia (n=1,057) |
|---|---|---|---|
| Age at death |  |  |  |
| - Mean (SD), years | 68.4 (14.3) | 71.1 (13.7) | 68.1 (14.4) |
| - Median (range), years | 71 (20–101) | 73 (34–97) | 70 (20–101) |
| - Missing, n (%) | 1 (0.1%) | 0 (0.0%) | 1 (0.1%) |
| Sex, n (%)* |  |  |  |
| - Male | 610 (52.5%) | 40 (38.5%) | 570 (53.9%) |
| - Female | 551 (47.5%) | 64 (61.5%) | 487 (46.1%) |
| Hospital, n (%)* |  |  |  |
| - Middelfart | 291 (25.1%) | 45 (43.3%) | 246 (23.3%) |
| - Sindssygehospitalet I Nykøbing på Sjælland | 274 (23.6%) | 20 (19.2%) | 254 (24.0%) |
| - Risskov | 256 (22.0%) | 18 (17.3%) | 238 (22.5%) |
| - Viborg | 118 (10.2%) | 4 (3.8%) | 114 (10.8%) |
| - Vordingborg | 81 (7.0%) | 1 (1.0%) | 80 (7.6%) |
| - Augustenborg | 25 (2.2%) | 6 (5.8%) | 19 (1.8%) |
| - Brønderslev | 16 (1.4%) | 0 (0.0%) | 16 (1.5%) |
| - Glostrup | 14 (1.2%) | 0 (0.0%) | 14 (1.3%) |
| - Aalborg | 4 (0.3%) | 0 (0.0%) | 4 (0.4%) |
| - Other | 82 (7.1%) | 10 (9.6%) | 72 (6.8%) |
| Decade of death/brain receipt, n (%) |  |  |  |
| - 1940s | 63 (5.4%) | 6 (5.8%) | 57 (5.4%) |
| - 1950s | 379 (32.6%) | 10 (9.6%) | 369 (34.9%) |
| - 1960s | 215 (18.5%) | 17 (16.3%) | 198 (18.7%) |
| - 1970s | 437 (37.6%) | 60 (57.7%) | 377 (35.7%) |
| - 1980–1982 | 66 (5.7%) | 11 (10.6%) | 55 (5.2%) |
| - Missing, n (%) | 1 (0.1%) | 0 (0.0%) | 1 (0.1%) |
| Neurological comorbidity, n (%)* |  |  |  |
| - Any neurological comorbidity | 119 (10.3%) | 3 (2.9%) | 116 (11.0%) |
| - Cerebrovascular disease | 43 (3.7%) | 1 (1.0%) | 42 (4.0%) |
| - Dementia | 35 (3.0%) | 0 (0.0%) | 35 (3.3%) |
| - Intellectual impairment | 30 (2.6%) | 0 (0.0%) | 30 (2.8%) |
| - Structural brain pathology | 19 (1.6%) | 2 (1.9%) | 17 (1.6%) |

\*These variables had no missing data.

### Descriptive neuropathological findings

The findings of the neuropathological reports by catatonia status are presented in Table 2. Overall neuropathological abnormalities, excluding age-related changes and lobotomy-related pathology, were identified in 969 of 1,161 individuals (83.5%). In patients with catatonia, 88 (84.6%) had a neuropathological abnormality, compared to 881 (83.3%) in those without catatonia.

**Table 2.** Descriptive neuropathological findings.

| Pathology category | Overall<br>(n=1,161) | Catatonia<br>(n=104) | No catatonia<br>(n=1,057) |
|---|---|---|---|
| Any neuropathological abnormality* | 969 (83.5%) | 88 (84.6%) | 881 (83.3%) |
| Vascular pathology | 777 (66.9%) | 67 (64.4%) | 710 (67.2%) |
| - Haemorrhage / haematoma | 39 (3.4%) | 2 (1.9%) | 37 (3.5%) |
| - Infarction / ischaemic lesions | 17 (1.5%) | 2 (1.9%) | 15 (1.4%) |
| - Vascular pathology (not otherwise specified) | 759 (65.4%) | 66 (63.5%) | 693 (65.6%) |
| Age-related changes / degeneration | 373 (32.1%) | 24 (23.1%) | 349 (33.0%) |
| - Mild | 159 (13.7%) | 11 (10.6%) | 148 (14.0%) |
| - Moderate | 96 (8.3%) | 2 (1.9%) | 94 (8.9%) |
| - Severe | 4 (0.3%) | 0 (0.0%) | 4 (0.4%) |
| - Unspecified | 114 (9.8%) | 11 (10.6%) | 103 (9.7%) |
| Neurodegeneration | 311 (26.8%) | 52 (50.0%) | 259 (24.5%) |
| - Alzheimer's pathology | 170 (14.6%) | 30 (28.8%) | 140 (13.2%) |
| - Neurodegeneration (Not otherwise specified) | 188 (16.2%) | 29 (27.9%) | 159 (15.0%) |
| - Pick's disease | 1 (0.1%) | 1 (1.0%) | 0 (0.0%) |
| Atrophy | 52 (4.5%) | 3 (2.9%) | 49 (4.6%) |
| Encephalomalacia | 178 (15.3%) | 17 (16.3%) | 161 (15.2%) |
| Lobotomy | 146 (12.6%) | 20 (19.2%) | 126 (11.9%) |
| Agonal changes | 79 (6.8%) | 4 (3.8%) | 75 (7.1%) |
| Tumours / neoplasia | 34 (2.9%) | 3 (2.9%) | 31 (2.9%) |
| Inflammatory pathology | 20 (1.7%) | 2 (1.9%) | 18 (1.7%) |
| Neuronal chromatic changes | 9 (0.8%) | 1 (1.0%) | 8 (0.8%) |
| Pigments / deposits | 7 (0.6%) | 0 (0.0%) | 7 (0.7%) |
| Brain abscess | 5 (0.4%) | 1 (1.0%) | 4 (0.4%) |
| Structural tissue loss | 5 (0.4%) | 0 (0.0%) | 5 (0.5%) |
| Gliosis | 5 (0.4%) | 1 (1.0%) | 4 (0.4%) |
| Encephalopathy | 4 (0.3%) | 1 (1.0%) | 3 (0.3%) |
| Cysts | 3 (0.3%) | 0 (0.0%) | 3 (0.3%) |
| Developmental/congenital abnormalities | 3 (0.3%) | 0 (0.0%) | 3 (0.3%) |
| Parkinsonism post-encephalitic | 1 (0.1%) | 0 (0.0%) | 1 (0.1%) |

\*Neuropathological abnormalities were considered to comprise all of the below categories except age-related changes and lobotomy.

Vascular pathological changes were the most common broad neuropathological category, affecting 66.9% of cases, followed by age-related changes (32.1%) and neurodegeneration (26.8%). Vascular pathology occurred at similar frequencies in catatonic and non-catatonic cases (64.4% vs. 67.2%). In contrast, neurodegeneration was more frequent among individuals with catatonia (50.0% vs. 24.5%), as were Alzheimer’s pathology (28.8% vs. 13.2%) and lobotomy (19.2% vs. 11.9%). The remaining pathological findings showed smaller differences between groups or were uncommon.

Evidence of lobotomy was identified in 146 cases overall (12.6%), including 20 catatonic cases (19.2%) and 126 non-catatonic cases (11.9%).

### Inferential analysis of neuropathological differences between catatonic and non-catatonic schizophrenia

In the primary analysis, neuropathological abnormalities were not associated with catatonia in the unadjusted analysis (OR 1.10, 95% CI 0.63 – 1.92) or the adjusted analysis (OR 0.82, 95% CI 0.44 – 1.53). Table 3 shows the results of the primary analysis and sensitivity analyses, as well as subgroup analyses using vascular pathology, neurodegeneration and Alzheimer’s pathology as independent variables. Sensitivity analyses for these subgroup analyses are presented in Supplementary Tables S5-S7

**Table 3.**
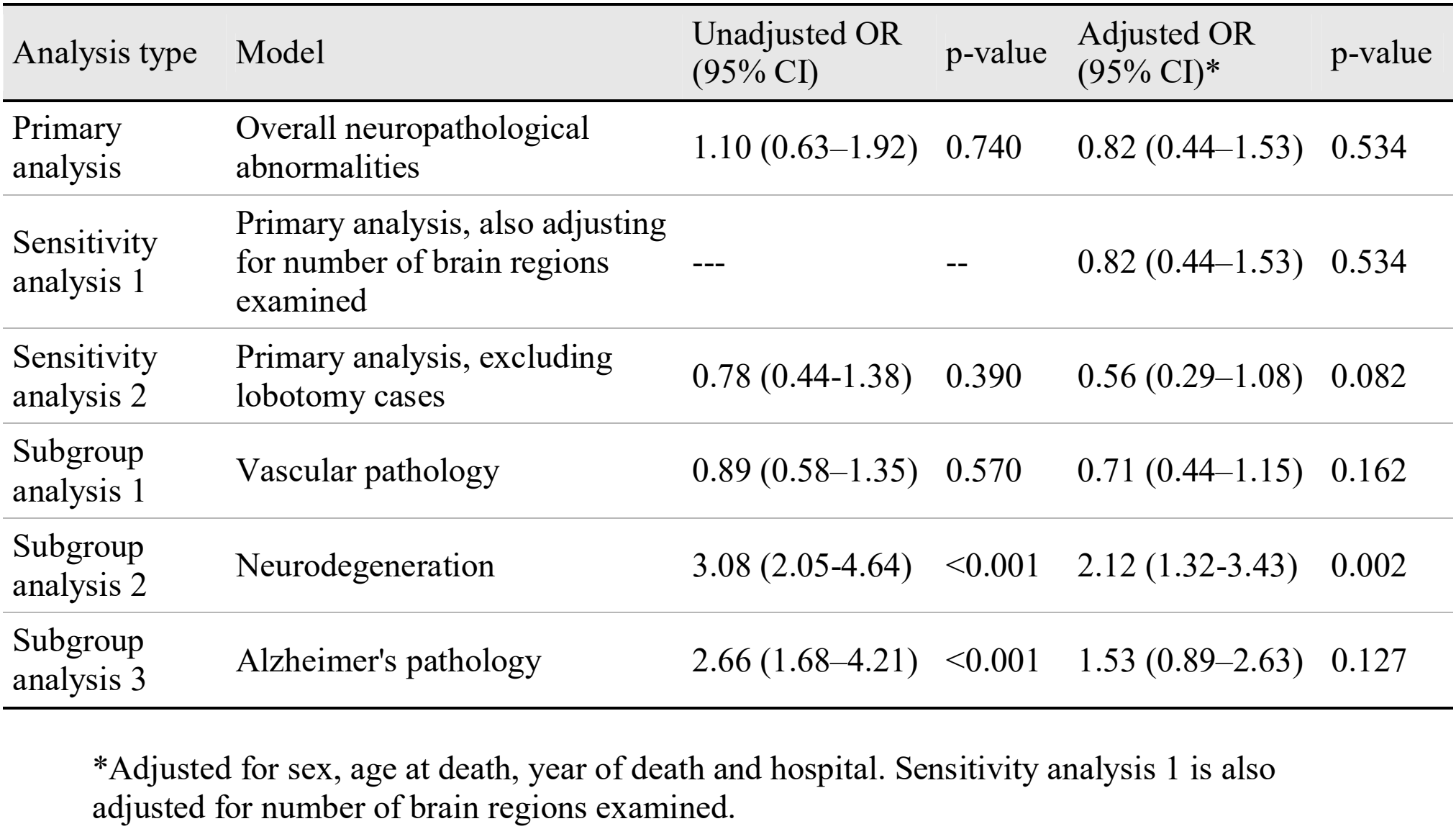
Results of logistic regression models using catatonia status as the dependent variable.

| Analysis type | Model | Unadjusted OR (95% CI) | p-value | Adjusted OR (95% CI)* | p-value |
|---|---|---|---|---|---|
| Primary analysis | Overall neuropathological abnormalities | 1.10 (0.63–1.92) | 0.740 | 0.82 (0.44–1.53) | 0.534 |
| Sensitivity analysis 1 | Primary analysis, also adjusting for number of brain regions examined | --- | -- | 0.82 (0.44–1.53) | 0.534 |
| Sensitivity analysis 2 | Primary analysis, excluding lobotomy cases | 0.78 (0.44-1.38) | 0.390 | 0.56 (0.29–1.08) | 0.082 |
| Subgroup analysis 1 | Vascular pathology | 0.89 (0.58–1.35) | 0.570 | 0.71 (0.44–1.15) | 0.162 |
| Subgroup analysis 2 | Neurodegeneration | 3.08 (2.05-4.64) | <0.001 | 2.12 (1.32-3.43) | 0.002 |
| Subgroup analysis 3 | Alzheimer's pathology | 2.66 (1.68–4.21) | <0.001 | 1.53 (0.89–2.63) | 0.127 |

\*Adjusted for sex, age at death, year of death and hospital. Sensitivity analysis 1 is also adjusted for number of brain regions examined.

Neurodegeneration was associated with increased odds of catatonia in the adjusted analysis (OR 2.12, 95% CI 1.32–3.43; P=0.002), and the association remained significant after exclusion of individuals with a history of lobotomy (OR 2.60, 95% CI 1.52–4.43; P<0.001). No significant associations were observed between catatonia and overall neuropathological abnormalities or vascular pathology in the primary adjusted analyses.

## Discussion

In what we believe to be the largest study of neuropathological findings in schizophrenia, including brains from 1161 individuals, we found that 83.5% had some form of pathology, excluding changes related to age or frontal lobotomy. Vascular pathology (66.9%) was the most frequently recorded neuropathological abnormality, followed by neurodegeneration (26.8%) and encephalomalacia (15.3%).

When individuals with and without catatonia were compared, there was no statistically significant difference in the presence of any recorded neuropathological abnormality (adjusted OR 0.82, 95% CI 0.44–1.53). However, neurodegeneration was recorded in 50.0% of individuals with catatonia compared with 24.5% without catatonia, with an adjusted odds ratio of 2.12 (95% CI 1.32–3.43). These findings raise the possibility that catatonia in schizophrenia may be associated with a distinct neuropathological profile.

The Danish Brain Collection is rich in its detailed qualitative descriptions and provides a rare opportunity to study the brains of patients with schizophrenia across a period spanning the pre-antipsychotic era and the subsequent introduction of pharmacological treatment. Unlike contemporary neuropathological studies, which use standardised neuropathological classification systems, the historical post-mortem reports relied on qualitative descriptive terminology, making direct comparisons with contemporary neuropathological findings difficult. However, the recorded neurodegenerative findings represent abnormalities interpreted by the reporting pathologist as pathological. In contrast, age-related changes were described using terms such as mild, moderate, ordinary and simple or expected, which did not clearly distinguish physiological ageing from pathological change. Further analyses of age-related changes were therefore not completed, although some overlap with recorded neurodegenerative pathology cannot be excluded. Furthermore, the neuropathological variables captured the presence rather than the extent or severity of recorded abnormalities and therefore cannot be interpreted as measures of pathological burden.

A further limitation relates to the diagnosis and characterisation of catatonia within the dataset. The classification of catatonia has itself been subject to evolving diagnostic criteria and variable clinical recognition ^18^, and although individuals had received a clinical diagnosis of catatonia, the data did not include details such as age at onset, duration, frequency or severity of symptoms. The recorded frequency of catatonia also varied between hospitals, with a markedly higher proportion at Middelfart. This may reflect differences in clinical recognition or diagnostic and recording practices between institutions, and although hospital of origin was included in the adjusted analyses, residual confounding cannot be excluded.

Another potential source of confounding is the introduction of antipsychotic medication. The brain collection spans 1945–1982, encompassing the introduction of antipsychotic drugs in the early 1950s. Individuals who died later in the study period may therefore have been exposed to different medical treatments. Although adjustment for year of death was included in the regression models, this could not distinguish the effects of antipsychotic treatment without access to individual clinical records.

Although this study recorded co-existing neuropathological and neurological diagnoses, it was not possible to assess the relative contribution of individual pathological processes to the observed neuropathology. This reflects a broader challenge within neuropathology, where ageing brains frequently contain multiple concomitant pathologies, complicating attempts to attribute specific clinical features to individual pathological processes ^29^.

Lobotomy was another potential confounding factor as it may contribute to neuropathological changes. However, following the exclusion of individuals who had received a lobotomy, the association between neurodegeneration and catatonia remained significant, with a slightly larger effect estimate than the primary adjusted model (OR 2.60, 95% CI 1.52–4.43).

A particularly notable finding is that – despite recorded neurodegeneration in 50.0% of the catatonia group compared with 24.5% of the non-catatonia group – none of the patients with catatonia had a clinical diagnosis of dementia. While Alzheimer-type pathological changes can be found at post-mortem in individuals who have been cognitively normal or only mildly impaired during life ^30^, several reports in the dataset described advanced and severe Alzheimer-type pathology, suggesting that this alone is unlikely to account for the complete absence of recorded dementia diagnoses in the catatonia group. If this finding can be replicated elsewhere, we consider that there are two possible explanations. Firstly, diagnostic overshadowing may mean that patients with catatonia are less likely to receive an appropriate diagnosis of dementia because cognitive deficits are incorrectly attributed to catatonia. Secondly, it is possible that Alzheimer’s pathology results in a specific neurodegenerative catatonic syndrome. Given that Alzheimer’s pathology was more frequent in the group with catatonia, it seems likely that the second hypothesis has at least some merit.

As neuropathological findings were assessed post-mortem and the timing of catatonia onset was unavailable, the temporal relationship between catatonia and these changes could not be established. Future studies comparing neuropathological findings with individuals’ clinical records could clarify whether degenerative pathology is present in individuals who developed catatonia early in life or whether catatonia emerged later alongside progressive neuropathological change. Re-examination of the brain tissue using modern techniques could determine whether the recorded neurodegenerative changes correspond to diagnoses using current classification systems, distinguish age-related changes from neurodegenerative pathology, and identify previously unrecognised pathology.

Despite these limitations, the findings of this study suggest that catatonia may identify a subgroup of individuals with schizophrenia characterised by increased neurodegenerative pathology, although there was no significant difference in the presence of any recorded neuropathological abnormality. These findings support further research into catatonia as a potentially distinct phenotype of schizophrenia and suggest that studying schizophrenia as a single disorder may obscure differences in its underlying pathology.

## Data Availability

On reasonable request, we will seek to share the data within the institutional restrictions of the policies of University College London and The Danish Brain Collection.

## Contributors

**Hannah Emily Smith:** Investigation, data curation, methodology, formal analysis, visualisation, writing – original draft, and writing – review and editing. Coded and classified the neuropathological records, conducted the statistical analyses, interpreted the findings, and drafted the manuscript.

**Jonathan P Rogers:** Conceptualisation, methodology, investigation, supervision, validation, and writing – review and editing. Developed the research question and provided ongoing guidance on coding decisions, study methodology, interpretation of findings, and manuscript development.

**Clara Simonsen:** Investigation. Translated the original Danish neuropathological records into English.

**Mette Scheller Nissen:** Conceptualisation. Contributed knowledge of the Danish Brain Collection and ideas informing the research.

**Martin Wirenfeldt Nielsen:** Resources and methodology. Provided study data and specialist advice on historical neuropathological findings and their classification.

**Anders Kristian Haakonsson:** Resources and methodology. Provided study data and specialist advice on historical neuropathological findings and their classification.

**Lindsey Sinclair:** Contributed specialist advice on the interpretation of Alzheimer’s pathology findings.

**Joseph Vijayanathan:** Methodology. Assisted in developing and agreeing the neuropathological coding framework.

**Morten Blaabjerg:** Resources and methodology. Provided study data and specialist advice on the Danish Brain Collection and historical neuropathological findings.

**Michael S Zandi:** Methodology. Advised on the research methodology and interpretation of findings.

## Data sharing

AI-assisted tools were used for grammatical correction, language editing, and polishing of the manuscript. AI was not used in the conduct of the research, including study design, data collection, data coding, statistical analysis, or the generation of scientific findings or conclusions.

