## Supplementary material for "Neuropathological abnormalities in 1161 patients with schizophrenia"

**Supplementary Table S1. Distribution of neurodegenerative findings by catatonia status**

| Neurodegenerative finding | Overall (n=1,161) | Catatonia (n=104) | No catatonia (n=1,057) |
| --- | --- | --- | --- |
| Cortical degeneration | 111 (9.6%) | 17 (16.3%) | 94 (8.9%) |
| Medial temporal–limbic degeneration | 22 (1.9%) | 4 (3.8%) | 18 (1.7%) |
| Frontal lobe degeneration | 17 (1.5%) | 1 (1.0%) | 16 (1.5%) |
| Temporal lobe degeneration | 11 (0.9%) | 3 (2.9%) | 8 (0.8%) |
| Unspecified degenerative change | 9 (0.8%) | 2 (1.9%) | 7 (0.7%) |
| Neuronal changes | 8 (0.7%) | 1 (1.0%) | 7 (0.7%) |
| Cerebellar degeneration | 8 (0.7%) | 2 (1.9%) | 6 (0.6%) |

**Supplementary Table S2. Exploratory associations between specific neurodegenerative findings and catatonia**

| Neurodegenerative finding | Unadjusted OR (95% CI) | p-value | Adjusted OR (95% CI) | p-value |
| --- | --- | --- | --- | --- |
| Cortical degeneration | 2.00 (1.14–3.51) | 0.015 | 1.51 (0.82–2.78) | 0.185 |
| Temporal lobe degeneration | 3.89 (1.02–14.91) | 0.047 | 2.26 (0.54–9.39) | 0.264 |
| Unspecified degenerative change | — | — | 6.40 (1.14–35.90) | 0.035 |

Note. Adjusted models were adjusted for age at death (per decade), sex, year of death (per decade) and hospital of origin. Atrophic findings were uncommon: cerebral atrophy was recorded in 3/104 (2.9%) catatonic and 33/1,057 (3.1%) non-catatonic cases, with no other atrophy subtype recorded among catatonic cases.

**Supplementary Table S3. Distribution of vascular pathological changes by subtype**

| Vascular pathological change | Overall n (%) | Catatonia n (%) | No catatonia n (%) |
| --- | --- | --- | --- |
| Vascular pathology | 759 (65.4%) | 66 (63.5%) | 693 (65.6%) |
| Arteriosclerosis | 378 (32.6%) | 28 (26.9%) | 350 (33.1%) |
| Arteriolosclerosis | 231 (19.9%) | 32 (30.8%) | 199 (18.8%) |
| Atherosclerosis | 203 (17.5%) | 24 (23.1%) | 179 (16.9%) |
| Vascular sclerosis | 147 (12.7%) | 6 (5.8%) | 141 (13.3%) |
| Arteriosclerotic encephalopathy | 12 (1.0%) | 0 (0.0%) | 12 (1.1%) |
| Other vascular findings* | 15 (1.3%) | 5 (4.8%) | 10 (0.9%) |

*Includes embolism, septic emboli, vascular malformations, thrombosis, arteriopathy and cerebral hyperaemia.

**Supplementary Table S4. Encephalitic and post-encephalitic pathology by catatonia status**

| Encephalitic pathology | Overall n (%) | Catatonia n (%) | No catatonia n (%) |
| --- | --- | --- | --- |
| Any encephalitic pathology | 14 (1.2%) | 1 (1.0%) | 13 (1.2%) |
| Encephalitic sequelae | 5 (0.4%) | 0 (0.0%) | 5 (0.5%) |
| Encephalitis | 4 (0.3%) | 1 (1.0%) | 3 (0.3%) |
| Suspected encephalitis | 3 (0.3%) | 0 (0.0%) | 3 (0.3%) |
| Meningoencephalitis | 2 (0.2%) | 0 (0.0%) | 2 (0.2%) |
| Post-encephalitic parkinsonism | 1 (0.1%) | 0 (0.0%) | 1 (0.1%) |

**Supplementary Table S5. Sensitivity analyses for the association between vascular pathology and catatonia**

| Analysis | n | OR (95% CI) | p-value |
| --- | --- | --- | --- |
| Unadjusted | 1,161 | 0.89 (0.58–1.35) | 0.570 |
| Primary adjusted model | 1,125 | 0.71 (0.44–1.15) | 0.162 |
| Adjusted + number of brain regions examined | 1,125 | 0.71 (0.44–1.15) | 0.166 |
| Adjusted, excluding individuals with lobotomy | 982 | 0.56 (0.33–0.94) | 0.027 |

*Note.* Primary adjusted models were adjusted for age at death (per decade), sex, year of death (per decade), and hospital of origin. Sensitivity analyses additionally adjusted for the number of brain regions examined or excluded individuals with a history of lobotomy. OR, odds ratio; CI, confidence interval.

Supplementary Table S6. Sensitivity analyses for the association between neurodegeneration and catatonia

| Analysis | n | OR (95% CI) | p-value |
| --- | --- | --- | --- |
| Unadjusted | 1,161 | 3.08 (2.05-4.64) | <0.001 |
| Primary adjusted model | 1,125 | 2.12 (1.32-3.43) | 0.002 |
| Adjusted + number of brain regions examined | 1,125 | 2.12 (1.31-3.42) | 0.002 |
| Adjusted, excluding individuals with lobotomy | 982 | 2.60 (1.52-4.43) | <0.001 |

*Note.* Primary adjusted models were adjusted for age at death (per decade), sex, year of death (per decade), and hospital of origin. Sensitivity analyses additionally adjusted for the number of brain regions examined or excluded individuals with a history of lobotomy. OR, odds ratio; CI, confidence interval.

Supplementary Table S7. Sensitivity analyses for the association between Alzheimer’s pathology and catatonia

| Analysis | n | OR (95% CI) | p-value |
| --- | --- | --- | --- |
| Unadjusted | 1,161 | 2.66 (1.68–4.21) | <0.001 |
| Primary adjusted model | 1,125 | 1.53 (0.89–2.63) | 0.127 |
| Adjusted + number of brain regions examined | 1,125 | 1.52 (0.88–2.62) | 0.135 |
| Adjusted, excluding individuals with lobotomy | 982 | 1.71 (0.93–3.13) | 0.085 |

*Note.* Primary adjusted models were adjusted for age at death (per decade), sex, year of death (per decade), and hospital of origin. Sensitivity analyses additionally adjusted for the number of brain regions examined or excluded individuals with a history of lobotomy. OR, odds ratio; CI, confidence interval.

**Supplementary Figure S1. Frequency of examination of anatomical brain regions, overall and by decade of brain receipt (1945–1982).**

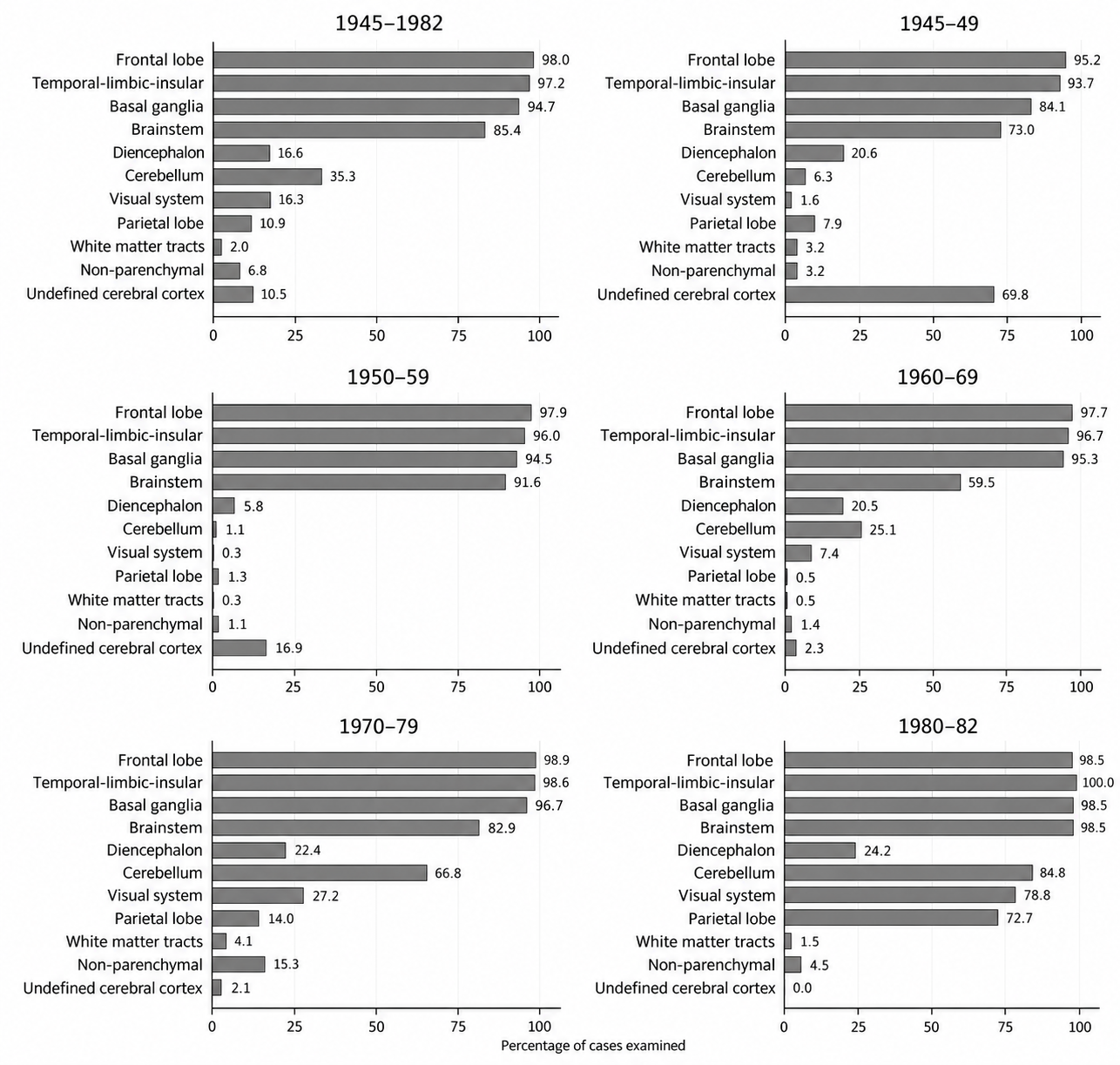
